# Demographic distributions of reports in six spontaneous reporting pharmacovigilance databases within Phavig Analyzer: comparison with the general population and with drug users

**DOI:** 10.64898/2026.12.19.26370947

**Authors:** Christine Wong, Lucía Reguero, Daniel Harris, Jaime Garcia Cantero, Francisco Rodríguez-Cabrera

**Author notes:** Corresponding author: Francisco Rodríguez-Cabrera, Phavig Analyzer, Pharos Vigilance.

## Abstract

**Introduction:** Spontaneous reporting databases are increasingly combined, but each reflects its population and health system.

**Objective:** To compare the age and sex of reports in six databases with the population and drug users.

**Methods:** We analysed domestic 2019-2025 reports in EudraVigilance (European Economic Area), the US Food and Drug Administration Adverse Event Reporting System (FAERS), the Vaccine Adverse Event Reporting System (VAERS), Canada Vigilance, VigiMed (Brazil) and the Japanese Adverse Drug Event Report database (JADER), integrated in the software Phavig Analyzer. Rate ratios compared reports per inhabitant aged ≥60, ≥80 and <1 year with the rest of the population, excluding vaccines except in VAERS. In four databases, reports for the 50 most used drugs were compared with users (Mantel-Haenszel rate ratios).

**Results:** Among 13,255,217 reports, ratios exceeded 1 in all databases for people aged ≥60 (1.90 [VAERS] to 4.00 [JADER]) and ≥80 years (1.58 [VAERS] to 4.21 [VigiMed]). Infant ratios were 0.37 (FAERS), 0.40 (Canada Vigilance) and 2.10 (VigiMed). Per user, median age-adjusted female:male ratios were 1.13-1.29 in EudraVigilance, FAERS and Canada Vigilance but 0.91 in JADER; median sex-adjusted older:younger ratios were 0.59 (Canada Vigilance, ≥85 versus 65-74 years) to 0.88 (JADER).

**Conclusions:** Older adults, who generally have a higher disease burden and greater medication use, generated more reports per inhabitant across all six databases (varying by up to 2.7-fold), yet fewer reports per user in the databases with drug-use data. Cross-database comparisons should therefore rely on per-capita rates, stratify by age and sex, and incorporate drug-use denominators whenever available.

**Key Points:**

- In all six databases, older people, who have more illnesses and take more medicines, had more reports per head of population than younger people, but how many more differed widely between databases.
- Among people taking the same medicines, older people had fewer reports than younger people in the four databases that could be assessed, although they are probably more prone to adverse reactions; women had more reports than men except in the Japanese database.
- Studies that compare or combine these databases should take into account each country’s age structure and, where possible, how many people of each age and sex take each medicine.

## 1 Introduction

Spontaneous reporting remains the main source of safety signals for marketed medicines. Large regional and national databases, such as EudraVigilance, the US Food and Drug Administration (FDA) Adverse Event Reporting System (FAERS), the Vaccine Adverse Event Reporting System (VAERS), Canada Vigilance, VigiMed and the Japanese Adverse Drug Event Report database (JADER), are increasingly analysed together, sometimes integrated into a single database, to gain power and to check whether a signal replicates across systems [1, 2]. Each database, however, reflects the system that feeds it. In VigiBase, 60.1% of reports concerned women, with more women than men in 96% of countries and the lowest regional share in Asia [3]. Among serious reports from Japan, 49% concerned women, compared with 57% in the rest of the world, and patients aged 70-89 years accounted for a larger share [4]. Reporters also differ: consumers submitted 46.3% of FAERS reports, whereas physicians submitted 78.4% of JADER reports [1]; and reporting rates per inhabitant differ widely between countries and over time [5].

The age and sex of reports can be compared with two denominators that answer different questions. Older people have more chronic diseases, take more medicines and are more susceptible to adverse drug reactions [6, 7], so they are expected to have more reports per inhabitant than younger people. Against the general population, an excess of reports in an age group therefore mixes how much the group uses medicines, how often it has reactions to them and how often those reactions are reported. Against the people who take each drug, the comparison removes differences in drug use, but not those in susceptibility. The few studies that used drug-use denominators were limited to one country. In Sweden, healthcare professionals’ reports per defined daily dose (DDD) were more frequent in women and, after age standardisation, in the oldest patients [8]. In the Netherlands, after accounting for the number of users of each drug, 89% of sex differences in drug-reaction combinations favoured women [9], and women had 1.31 times as many reports per user as men for angiotensin-converting enzyme (ACE) inhibitors [10]. Against a different denominator, adverse drug reactions systematically recorded in emergency departments, patients older than 80 years accounted for 27.3% of cases but only 10.8% of spontaneous reports [11].

We are not aware of any study that has compared, with a common method, the age and sex distribution of reports in several of these databases against both denominators. This study had two aims: to compare, across six databases, the reporting rates of patients aged ≥60 years, ≥80 years and <1 year with those of the rest of the general population of their country or region; and, in the four databases with public drug-use data by sex and age, to compare the demographics of reports for the 50 most used drugs with those of their users, adjusting for sex and age.

## 2 Methods

### 2.1 Design and Data Sources

We conducted a retrospective descriptive study of the integrated database of Phavig Analyzer (build of 16 December 2026), which maps six spontaneous reporting databases onto a common data model: EudraVigilance, of the European Medicines Agency [12]; FAERS, of the FDA; VAERS, co-managed by the FDA and the Centers for Disease Control and Prevention [13]; Canada Vigilance, of Health Canada; VigiMed, of the Brazilian Health Regulatory Agency (Anvisa); and JADER, of the Japanese Pharmaceuticals and Medical Devices Agency (PMDA) [2]. We included reports flagged as valid by the Analyzer and received between 1 January 2019 and 31 December 2025, the seven complete years in which all six databases were active. So that numerators and denominators referred to the same population, we used domestic reports only: those from the European Economic Area (EEA) in EudraVigilance, those from the USA in FAERS and VAERS, and all reports in Canada Vigilance, VigiMed and JADER (Fig. 1). Duplicates were not removed; with the Analyzer’s balanced deduplication threshold, redundant reports made up 0.01% (VAERS) to 0.46% (Canada Vigilance) of reports. Queries ran in read-only mode on the computer holding the databases, and only aggregated counts left it. The study is reported following the Strengthening the Reporting of Observational Studies in Epidemiology (STROBE) statement [14], as far as it applies to a descriptive analysis of aggregated data.

**Fig. 1.**
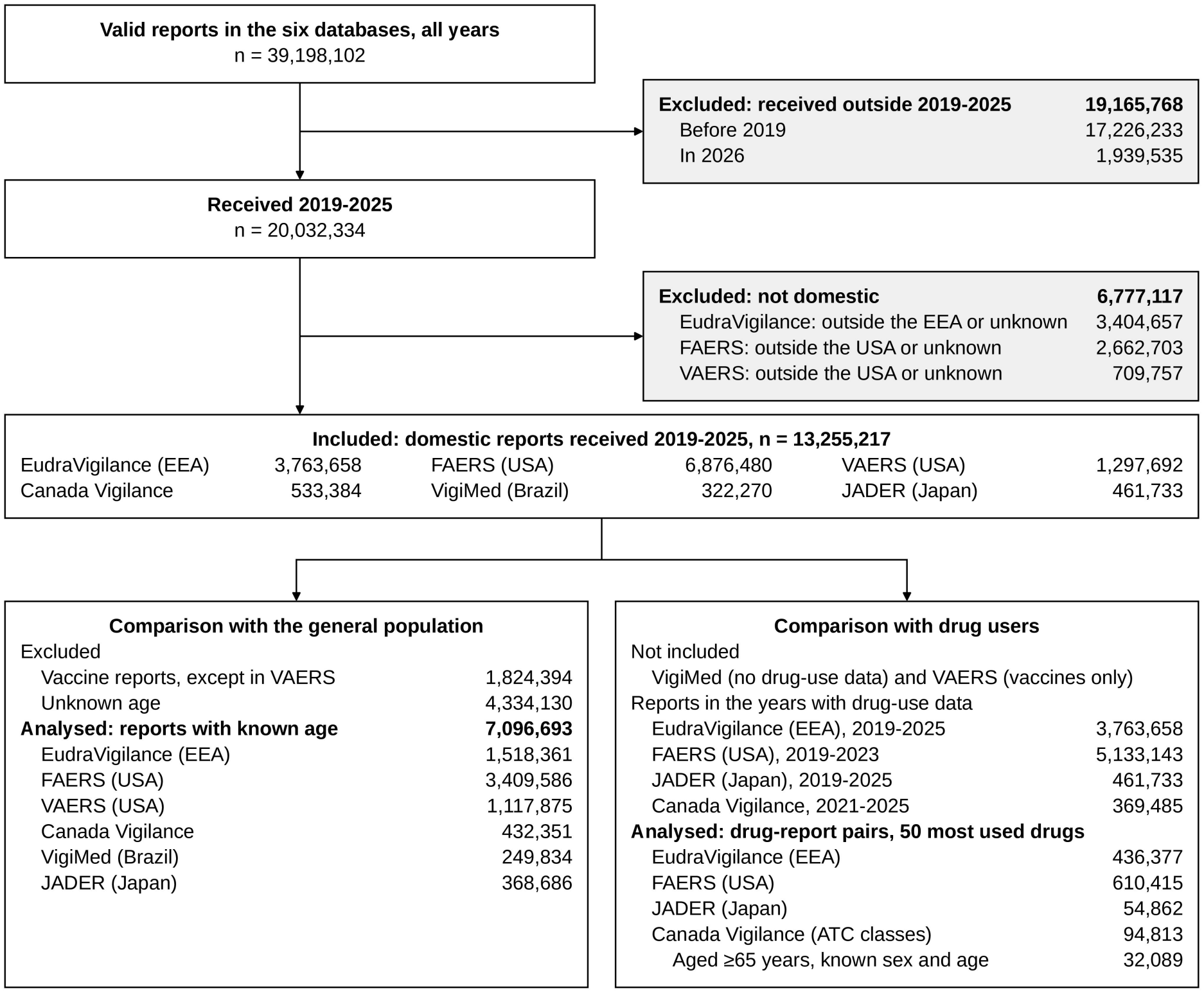
Selection of the reports included in the study and in each comparison. Not domestic: reports from outside the EEA in EudraVigilance or from outside the USA in FAERS and VAERS, or of unknown origin; all reports in Canada Vigilance, VigiMed and JADER are domestic. In the comparison with the general population, vaccine reports were included in a sensitivity analysis, and in JADER known age means a known age decade. In the comparison with drug users, a report listing two of the drugs counts once for each (drug-report pairs); in Canada Vigilance the drugs are ATC level-4 classes and the comparison was limited to people aged ≥65 years. ATC Anatomical Therapeutic Chemical, EEA European Economic Area, FAERS US Food and Drug Administration Adverse Event Reporting System, JADER Japanese Adverse Drug Event Report database, n number of reports, VAERS Vaccine Adverse Event Reporting System

### 2.2 Age and Sex

Exact age in years was available in FAERS, Canada Vigilance, VAERS and VigiMed. JADER records age in decades and EudraVigilance in groups (0-1 month, 2 months-2 years, 3-11, 12-17, 18-64, 65-85 and >85 years). In JADER, categories without a decade (child, adolescent, adult, elderly, fetus and pregnancy trimester) were treated as unknown age; a sensitivity analysis counted ’elderly’ as ≥60 years. Age percentages were calculated over reports with known age, and sex percentages over reports with known sex.

### 2.3 Comparison with the General Population

For each age group, the reporting rate ratio is the number of reports per inhabitant in the group divided by the number of reports per inhabitant in the rest of the population of the same country or region. If *p* is the group’s share of reports with known age and *q* its share of the population, the rate ratio equals [*p*/(1 -*p*)]/[*q*/(1 -*q*)]; a ratio of 1 means that the group has as many reports per inhabitant as the rest of the population. This assumes that reports with unknown age are distributed like those with known age. Person-years for 2019-2025 by single year of age and sex were taken from the United Nations World Population Prospects 2024, medium variant, in which 2024 and 2025 are projections [15]; for EudraVigilance, the 30 EEA countries were summed. 95% confidence intervals (CIs) were derived from the Wilson interval of *p* [16], treating the population as fixed. We preferred this measure to the more intuitive proportion ratio (*p*/*q*) because the latter cannot exceed 1/*q*, a ceiling that is lower in older populations: for people aged ≥60 years it was 2.83 in Japan and 6.59 in Brazil.

The cut-offs were ≥60 years, ≥80 years and <1 year. In EudraVigilance we used the closest cut-offs its groups allow (≥65, >85 and <3 years), and in JADER, which does not separate infants, <10 years. Ratios were calculated overall, for each sex relative to the population of the same sex, and for each year. The main analysis excluded reports with a vaccine (Anatomical Therapeutic Chemical [ATC] code J07) as a suspect or interacting drug, except in VAERS, which covers only vaccines; a sensitivity analysis included all reports.

### 2.4 Comparison with Drug Users

We included the four databases with public data on drug use by drug, sex and age (Table 1). No such data were available for Brazil, so VigiMed was not included, and VAERS covers only vaccines. Because EEA-wide data by sex and age do not exist, Denmark served as a proxy for EudraVigilance: the proportion of Danes of each sex and age group with at least one prescription of the drug [17] was multiplied by the EEA person-years of the same sex and age.

**Table 1.** Drug-use sources and design of the comparison with drug users.

|  | **EudraVigilance (EEA)** | **FAERS (USA)** | **JADER (Japan)** | **Canada Vigilance** |
|---|---|---|---|---|
| Drug-use source | Medstat (Denmark) [17] | Medical Expenditure Panel Survey [18] | NDB Open Data, 10th edition [19] | CIHI, prescribed drug use among seniors [21] |
| Drug-use period | 2019-2025 | 2019-2023 | Fiscal year 2023 | 2021-2025 |
| Denominator | Prescription users: Danish prevalence by sex and age × EEA person-years | Users with ≥1 fill, survey-weighted | DDD dispensed | Public-plan users aged ≥65 years |
| Unit of analysis | Active substance | Active substance | Active substance | ATC level-4 class |
| Criterion for the top 50 | DID in Denmark | DID in the USA | DID in Japan | Users aged ≥65 years |
| Reports | EEA, 2019-2025 | USA, 2019-2023 | Japan, 2019-2025 | Canada, 2021-2025 |
| Age strata (years) | 0-17, 18-64, ≥65 | 0-17, 18-64, ≥65 | 0-19, 20-59, ≥60 | 65-74, 75-84, ≥85 |
| Age contrast (years) | ≥65 vs 18-64 | ≥65 vs 18-64 | ≥60 vs 20-59 | ≥85 vs 65-74 |
| Also sold OTC (excluded from summaries) | 4 drugs | 8 drugs | 7 drugs | 11 classes |

ATC Anatomical Therapeutic Chemical, CIHI Canadian Institute for Health Information, DDD WHO defined daily dose [20], DID DDD per 1000 inhabitants per day, EEA European Economic Area, FAERS US Food and Drug Administration Adverse Event Reporting System, JADER Japanese Adverse Drug Event Report database, NDB National Database of Health Insurance Claims of Japan, OTC over the counter, WHO World Health Organization

For FAERS, users came from the public prescribed-medicines and person files of the Medical Expenditure Panel Survey (MEPS) [18], with survey weights for the US civilian non-institutionalised population, and were compared with reports from the same years (2019-2023). For JADER, quantities dispensed under public health insurance by sex and 5-year age group [19] were converted into DDD [20] using each product’s strength from the official price list; this denominator is therefore treatment volume, not persons. For Canada Vigilance, the Canadian Institute for Health Information (CIHI) publishes use only by ATC level-4 class among people aged ≥65 years covered by the public drug plans of the ten provinces and Yukon [21], so the comparison was made by class and within that age group. Fixed-dose combinations were excluded throughout, as were topical classes in Canada Vigilance. Drug names in the consumption sources were linked to World Health Organization (WHO) ATC codes by name, with manual corrections.

A report was attributed to a drug if that drug, or an active substance of the class, was suspect or interacting; a report with two listed drugs counted for both. For each drug we calculated the percentage of women and of older people among reports and among users (or DDD), and their crude ratio.

### 2.5 Statistical Analysis

We estimated Mantel-Haenszel rate ratios of reports per user (per DDD in JADER), with the Greenland-Robins variance and 95% CIs [22]. The female:male ratio was stratified by the age groups in Table 1 and was not calculated when either sex accounted for <5% of users. The older:younger ratio was stratified by sex, using the age contrast that each source allowed (Table 1). Drugs also sold over the counter (OTC) in each country (in Denmark, those with <50% of DDD dispensed on prescription) were excluded from the summaries, because the consumption sources record only prescribed use. For each database we report the number of drugs in which the share of women or of older people was higher in reports than in users, the median adjusted ratio and the number of drugs whose 95% CI excluded 1. Analyses were performed in Python 3 (pandas, NumPy, DuckDB and matplotlib). A large language model, Claude (Anthropic), was used to check the analysis code and to review the manuscript under the authors’ direction; CW performed and checked any major corrections.

## 3 Results

### 3.1 Characteristics of the Reports

We included 13,255,217 reports from 2019-2025 (Fig. 1, Table 2). FAERS contributed more than half and had the highest crude rate, 2,931 reports per million person-years, compared with 219 in VigiMed. Vaccines accounted for 45.8% of EEA reports in EudraVigilance; women accounted for 60-66% of reports with known sex in all databases except JADER (49.5%); and age was known in 49.7% of FAERS reports and in 83-88% of the others.

**Table 2.** Characteristics of the domestic reports included, 2019-2025.

| **Database** | **Reports** | **Rate per million person-years** | **Vaccine suspect (%)** | **Women (% of known sex)** | **Known age (%)** | **HCP reporter (% of known)** | **Serious (%)** |
|---|---|---|---|---|---|---|---|
| EudraVigilance (EEA) | 3,763,658 | 1,184 | 45.8 | 64.7 | 83.6 | 55.5 | 33.1 |
| FAERS (USA) | 6,876,480 | 2,931 | 0.2 | 61.3 | 49.7 | 39.5 | 40.3 |
| Canada Vigilance | 533,384 | 1,934 | 2.6 | 60.4 | 83.2 | 72.3 | 73.8 |
| VigiMed (Brazil) | 322,270 | 219 | 11.8 | 62.6 | 88.2 | 73.7 | 45.1 |
| JADER (Japan) | 461,733 | 527 | 8.1 | 49.5 | 87.4 | >99.9 | 100<sup>a</sup> |
| VAERS (USA) | 1,297,692 | 553 | 100 | 66.0 | 86.1 | n/a | 10.4 |

Crude rate with World Bank population. Known age: in JADER, known decade. Serious: Analyzer rule (serious, fatal or death term).
EEA European Economic Area, FAERS US Food and Drug Administration Adverse Event Reporting System, HCP healthcare professional, JADER Japanese Adverse Drug Event Report database, n/a not available in the integrated database, VAERS Vaccine Adverse Event Reporting System
<sup>a</sup>The Analyzer rule classifies all JADER reports as serious.

### 3.2 Comparison with the General Population

Excluding vaccines, patients aged ≥60 years had more reports per inhabitant than the rest of the population in all databases (Table 3, Fig. 2). The highest rate ratio was found in JADER, 4.00 (95% CI 3.97-4.03), followed by VigiMed, 3.28 (3.25-3.30), and FAERS, 3.09 (3.08-3.09); the lowest was in VAERS, 1.90 (1.89-1.91). For people aged ≥80 years, the highest was in VigiMed, 4.21 (4.15-4.28), and the lowest again in VAERS, 1.58 (1.57-1.59). The database with the highest ratio was the same in every year from 2019 to 2025: JADER for ≥60 years (3.84-4.23) and VigiMed for ≥80 years (3.62-4.73). With the proportion ratio, VigiMed would have ranked above JADER for ≥60 years (2.44 vs 1.94), but in Japan that ratio cannot exceed 2.83.

**Fig. 2.**
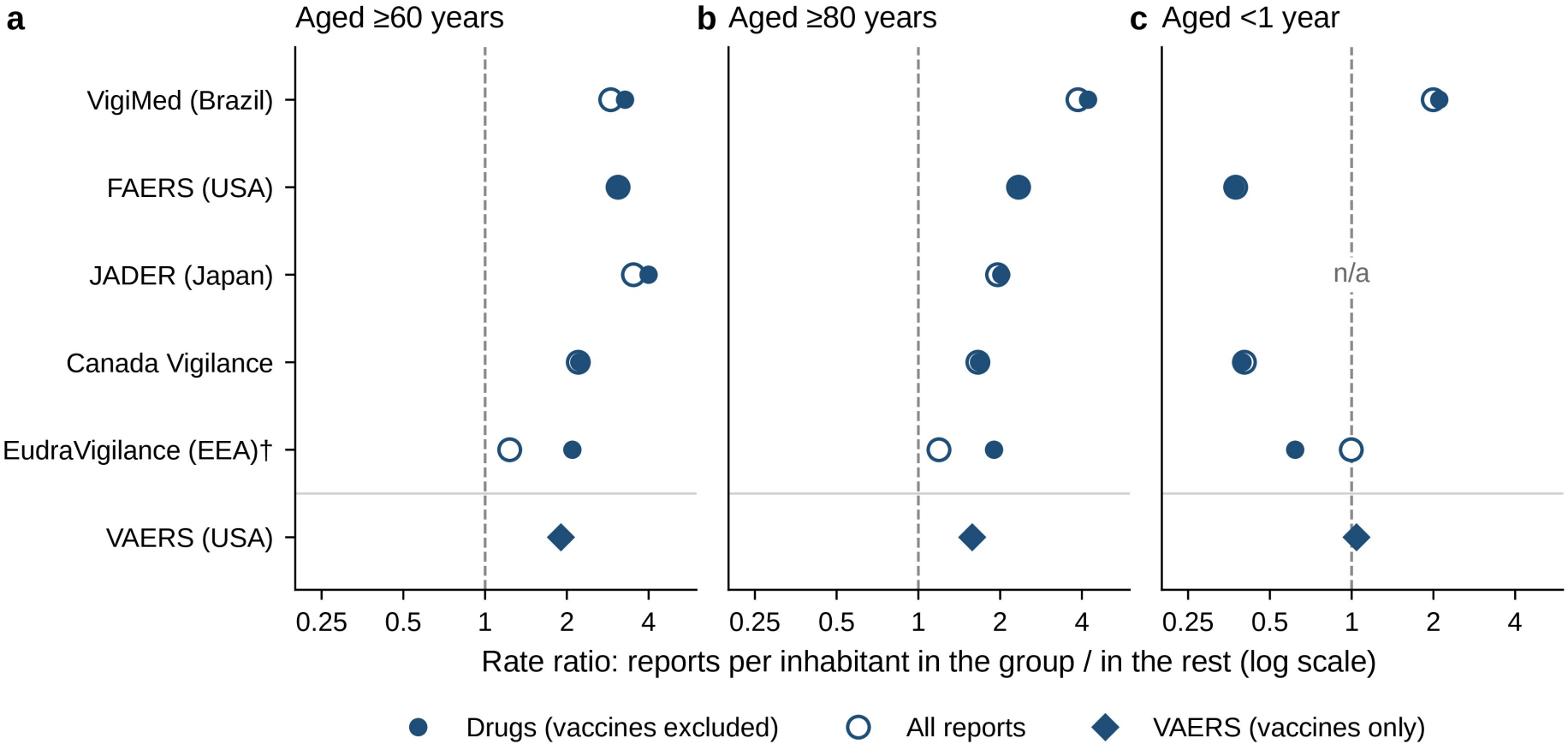
Reporting rate ratio relative to the rest of the population, by database, 2019-2025: **a** aged ≥60 years; **b** aged ≥80 years; **c** aged <1 year. Filled circles: drug reports excluding vaccines; open circles: all reports; diamonds: VAERS (vaccines only). Rate ratio: reports per inhabitant in the group divided by those in the rest of the population of the same country or region. 95% confidence intervals are narrower than the symbols. Log scale. †EudraVigilance: ≥65 years, >85 years and <3 years. EEA European Economic Area, FAERS US Food and Drug Administration Adverse Event Reporting System, JADER Japanese Adverse Drug Event Report database, n/a not available (JADER does not separate infants), VAERS Vaccine Adverse Event Reporting System

**Table 3.** Share of each age group among reports and in the population, and reporting rate ratio relative to the rest of the population (RR, 95% CI), 2019-2025, excluding vaccine reports except in VAERS

| **Database** | **≥60 years: % reports / % population** | **≥60 years: RR (95% CI)** | **≥80 years: % reports / % population** | **≥80 years: RR (95% CI)** | **<1 year: % reports / % population** | **<1 year: RR (95% CI)** |
|---|---|---|---|---|---|---|
| VigiMed (Brazil) | 36.9 / 15.2 | 3.28 (3.25-3.30) | 7.4 / 1.9 | 4.21 (4.15-4.28) | 2.6 / 1.3 | 2.10 (2.05-2.15) |
| FAERS (USA) | 48.3 / 23.3 | 3.09 (3.08-3.09) | 8.5 / 3.8 | 2.34 (2.33-2.35) | 0.4 / 1.1 | 0.37 (0.37-0.38) |
| JADER (Japan) | 68.7 / 35.4 | 4.00 (3.97-4.03) | 18.2 / 9.9 | 2.02 (2.00-2.04) | 2.5 / 7.5<sup>b</sup> | 0.31 (0.31-0.32)<sup>b</sup> |
| Canada Vigilance | 43.4 / 25.7 | 2.22 (2.21-2.24) | 7.5 / 4.6 | 1.67 (1.65-1.69) | 0.4 / 0.9 | 0.40 (0.38-0.42) |
| EudraVigilance (EEA)<sup>a</sup> | 36.2 / 21.3 | 2.10 (2.09-2.10) | 4.7 / 2.5 | 1.90 (1.89-1.91) | 1.7 / 2.7 | 0.62 (0.61-0.63) |
| VAERS (USA), vaccines only | 36.6 / 23.3 | 1.90 (1.89-1.91) | 5.9 / 3.8 | 1.58 (1.57-1.59) | 1.1 / 1.1 | 1.04 (1.02-1.06) |

% reports / % population: share of the group among reports with known age and in the population of the same country or region. Reporting rate ratio: reports per inhabitant in the group divided by reports per inhabitant in the rest of the population.
CI confidence interval, EEA European Economic Area, FAERS US Food and Drug Administration Adverse Event Reporting System, JADER Japanese Adverse Drug Event Report database, RR reporting rate ratio, VAERS Vaccine Adverse Event Reporting System
<sup>a</sup>EudraVigilance cut-offs: ≥65 years, >85 years and <3 years. <sup>b</sup><10 years: JADER does not separate infants.

Infants had fewer reports per inhabitant than the rest of the population in FAERS (0.37) and Canada Vigilance (0.40), as did children aged <3 years in EudraVigilance (0.62) and <10 years in JADER (0.31), whereas infants had more in VigiMed (2.10). In VAERS, the overall ratio was close to 1 (1.04) but varied widely between years, from 0.22 in 2021, the year of mass COVID-19 vaccination of adults, to 5.22 in 2025.

In all six databases, the ratio for older people was higher in men than in women, each sex being compared with the population of the same sex; for people aged ≥80 years (>85 years in EudraVigilance), it ranged from 2.42 to 5.55 in men and from 1.17 to 3.41 in women (Online Resource 1, Table S5). Including vaccines barely changed the ratios in FAERS and Canada Vigilance, lowered those for older people in JADER and VigiMed (for ≥80 years, from 2.02 to 1.96 and from 4.21 to 3.87, respectively) and changed those of EudraVigilance markedly (1.23 for ≥65 years, 1.19 for >85 years and 1.00 for <3 years), because many of its vaccine reports concerned adults aged 18-64 years. In JADER, counting ’elderly’ reports without a decade as ≥60 years raised the ratio from 4.00 to 4.15.

### 3.3 Comparison with Drug Users

The user comparison included 436,377 drug-report pairs in EudraVigilance, 610,415 in FAERS, 54,862 in JADER (from 46,219 cases) and 94,813 class-report pairs in Canada Vigilance (from 59,397 cases), of which 32,089 concerned people aged ≥65 years with known sex and age (Fig. 1, Table 4). In EudraVigilance, FAERS and Canada Vigilance, women had more reports per user than men for most drugs, with median adjusted ratios of 1.13 to 1.29 (Fig. 3a). JADER was the exception: the share of women in reports exceeded that in consumption for only 18 of the 50 drugs, the median ratio was 0.91, and more drugs had ratios significantly below 1 (13) than above 1 (7).

**Fig. 3.**
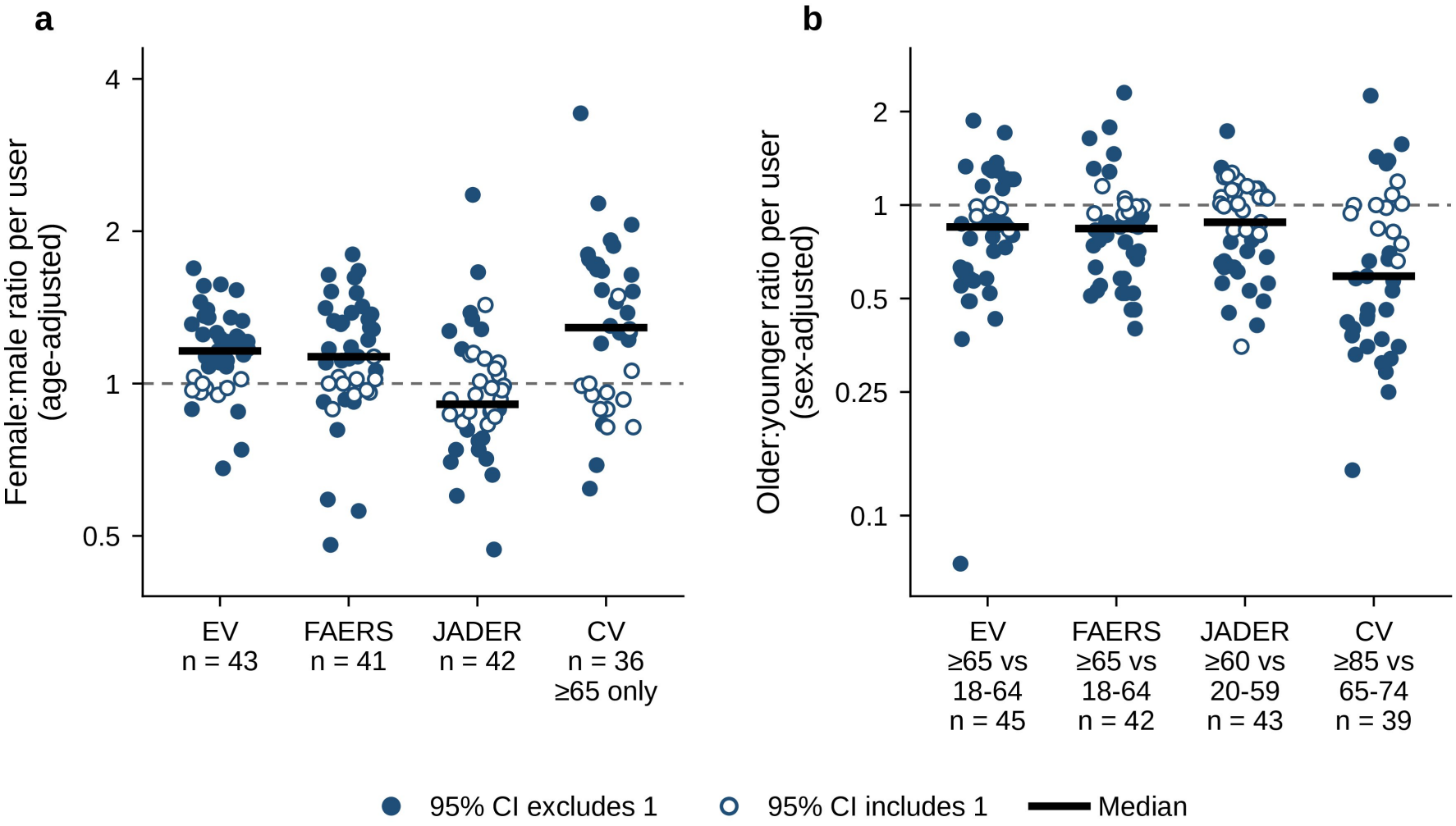
Adjusted rate ratios of reports per user, by drug and database. **a** Female versus male, adjusted for age (in Canada Vigilance, people aged ≥65 years only). **b** Older versus younger, adjusted for sex; the age contrast allowed by each drug-use source is shown under each database. Each point is a prescription-only drug (an ATC level-4 class in Canada Vigilance), filled if the 95% CI excludes 1. Black bars mark the median. In JADER, the ratio is per defined daily dose. Log scale. ATC Anatomical Therapeutic Chemical, CI confidence interval, CV Canada Vigilance, EV EudraVigilance, FAERS US Food and Drug Administration Adverse Event Reporting System, JADER Japanese Adverse Drug Event Report database, n number of drugs or classes with a calculable ratio

**Table 4.** Reports for the 50 most used drugs versus their users: summary by database.

|  | **EudraVigilance (EEA)** | **FAERS (USA)** | **JADER (Japan)** | **Canada Vigilance** |
|---|---|---|---|---|
| Drug-report pairs | 436,377 | 610,415 | 54,862 | 94,813<sup>a</sup> |
| Known age per drug, median (range), % | 78.9 (35.5-91.9) | 57.3 (25.1-70.0) | 94.4 (85.3-100) | 86.3 (45.9-95.5) |
| Drugs with a higher % of women in reports than in users | 39 of 50 | 41 of 50 | 18 of 50 | 33 of 50 |
| Age-adjusted female:male ratio, median | 1.16 | 1.13 | 0.91 | 1.29 |
| 95% CI above 1 / below 1 | 31 / 4 of 43 | 24 / 7 of 41 | 7 / 13 of 42 | 21 / 3 of 36 |
| Age contrast (years) | ≥65 vs 18-64 | ≥65 vs 18-64 | ≥60 vs 20-59 | ≥85 vs 65-74 |
| Drugs with a lower % of older people in reports than in users | 36 of 50 | 36 of 50 | 39 of 50 | 39 of 50 |
| Sex-adjusted older:younger ratio, median | 0.85 | 0.84 | 0.88 | 0.59 |
| 95% CI below 1 / above 1 | 28 / 12 of 45 | 28 / 6 of 42 | 17 / 2 of 43 | 23 / 5 of 39 |

Counts "of 50" include all drugs; medians and CI counts include only prescription-only drugs with a calculable ratio. In JADER, the denominator is DDD; in Canada Vigilance, ATC level-4 classes and only people aged ≥65 years.
ATC Anatomical Therapeutic Chemical, CI confidence interval, DDD defined daily dose, EEA European Economic Area, FAERS US Food and Drug Administration Adverse Event Reporting System, JADER Japanese Adverse Drug Event Report database
<sup>a</sup>Class-report pairs at all ages; 32,089 of them concerned people aged ≥65 years with known sex and age.

Older people had fewer reports per user than younger people in all four databases (Fig. 3b). The share of older people was lower in reports than in users for 36 to 39 of the 50 drugs in each database, and the median sex-adjusted ratio was 0.84-0.88 in EudraVigilance, FAERS and JADER and 0.59 in Canada Vigilance, where the contrast was ≥85 versus 65-74 years. Among ratios whose 95% CI excluded 1, values ranged from 0.07 (0.06-0.08) for estradiol to 1.87 (1.77-1.98) for candesartan in EudraVigilance, and from 0.14 (0.12-0.17) for diazepine, oxazepine and thiazepine antipsychotics to 2.25 (1.87-2.70) for broad-spectrum penicillins in Canada Vigilance. In Canada Vigilance, people aged ≥85 years made up 10.2% of reports in those aged ≥65 years (2021-2025), but 13.8% of public-plan users and 11.9% of the population of that age. Drug-level results are given in Online Resource 1 (Tables S1-S4) and Online Resource 2 (Figs. S1-S4).

## 4 Discussion

### 4.1 Principal Findings

In all six databases, older people had more reports per inhabitant than the rest of the population, as expected from their greater morbidity and drug use, but the rate ratio varied between databases by up to 2.1-fold for people aged ≥60 years and 2.7-fold for those aged ≥80 years. Relative to the people taking the drugs, the picture reversed: in the four databases with drug-use data, most of the 50 most used drugs had fewer reports per user in older than in younger adults, and in Canada the gap widened in people aged ≥85 years. The excess of women in EudraVigilance, FAERS and Canada Vigilance persisted after adjusting for users’ age, but did not appear in JADER.

### 4.2 Age Structure and Health Coverage

A country’s age structure enters the population comparison in two ways. The first is intended: the rate ratio compares reports per inhabitant, so the same share of reports from older people yields a higher ratio where older people make up a smaller part of the population. In VigiMed, people aged ≥80 years accounted for a share of reports similar to that in FAERS and Canada Vigilance (7.4% vs 8.5% and 7.5%), but for half or less of the population share (1.9% vs 3.8% and 4.6%); its high ratio means that, per inhabitant, older Brazilians have many more reports than the rest of the population, not that the database holds more reports from older people. The second is an artefact of the measure: the proportion ratio has a ceiling that falls as the population ages, and with it Japan would have ranked below Brazil for people aged ≥60 years. With the rate ratio, JADER ranks first in that group, consistent with VigiBase data in which patients aged 70-79 years (26% vs 17%) and 80-89 years (15% vs 9%) accounted for a larger share of serious reports from Japan than from the rest of the world [4]. The high rate ratio for infants in VigiMed, in contrast with the low ratios in FAERS and Canada Vigilance, might reflect the weight of hospital-based reporting in Brazil, which we did not verify.

Health coverage is another source of differences that the population comparison does not capture. For a reaction to reach a database, the patient must receive the drug and, unless reporting it personally, have a professional who reports it; both depend on how each health system covers each age group. In the USA, insurance coverage rises sharply at 65 years with Medicare [23], whereas in Japan public insurance has covered almost the entire population since 1961 [24]. Such differences can raise or lower the ratio for older people without any change in the propensity to report: if younger adults in a country have less access to medicines than older adults, the ratio for older people rises. The comparison with users captures much of this effect, because its denominators measure the use of each drug by age and sex within each system (users or, in JADER, DDD); it does not for EudraVigilance, where Danish use replaces that of the EEA, or for VigiMed and VAERS, for which we had no drug-use data by age.

That the rate ratio for older people was higher in men than in women in all six databases is consistent with the age distribution of the female excess: in VigiBase, the proportion of women peaks between 18 and 44 years [3], so reports in women weigh more towards younger adults. Vaccines markedly changed the profile of EudraVigilance, in line with the volume of COVID-19 vaccine reports it received in 2021, much larger than that of VAERS [25]; age comparisons across databases should therefore separate vaccines from other drugs.

### 4.3 Older People and Women Relative to Drug Users

That older people had fewer reports per user in all four databases suggests that their excess relative to the population reflects their greater morbidity and drug use rather than more frequent reporting of their reactions. Because older people are probably more susceptible to adverse reactions [7], fewer reports per user may mean that a smaller share of their reactions is reported. In older patients, a reaction often presents as a problem already common at that age, such as falls, dizziness or confusion, and is more easily attributed to age or comorbidity [7]; polypharmacy also makes it harder to single out a drug: compared with reactions systematically recorded in emergency departments, spontaneous reports concerned younger patients (median 61 vs 73 years) taking fewer drugs (median 2 vs 7) [11]. In addition, many reactions occur early in treatment, and younger users probably include more new and short treatments than older users, who are often chronic users; our denominators do not distinguish new from prevalent users. Our results contrast with those from Sweden, where healthcare professionals’ reports per DDD were more frequent in the oldest patients after age standardisation [8]. That study related all reports to all dispensed DDD, included only professional reports and covered 2008-2011, whereas we compared drug by drug and included reports from any source; in JADER, whose denominator is also DDD, the median ratio for people aged ≥60 years was 0.88, similar to that of the databases with person denominators.

The excess of women per user in EudraVigilance, FAERS and Canada Vigilance agrees with Dutch studies that accounted for drug use [9, 10]: our medians, 1.13 to 1.29, are of the same order as the ratio of 1.31 (95% CI 1.27-1.35) found for ACE inhibitors [10]. Pharmacokinetic differences that increase women’s exposure at equal doses may contribute [26], as may differences in how symptoms are perceived and communicated; in the Netherlands, patient and professional reports showed similar sex differences [9]. JADER is the exception, and not because women use fewer drugs, since the ratio already accounts for each sex’s DDD. This is consistent with the lower share of women in Japanese reports in VigiBase (49% vs 57%) [4] and in Asian reports in general [3]. In JADER, almost all reports come from physicians or companies and very few from patients [1]; our data cannot tell whether this, clinical practice or the DDD denominator explains the difference.

Some drug-level extremes reflect how reports and use were matched rather than reporting itself: EudraVigilance estradiol reports cover any route and indication, whereas Danish users are those of systemic estradiol, and clozapine dominates the Canadian antipsychotic class (28,720 mentions vs 4,371 for quetiapine), whose users CIHI does not separate. In FAERS, the 64,966 valsartan reports, with only 25% known age and a female:male ratio of 0.59, probably reflect the 2018 nitrosamine recall and subsequent litigation, which we did not verify.

### 4.4 Implications

First, the age and sex composition of reports matches neither the population nor the users, and each database departs from them differently; cross-database comparisons should stratify or standardise by age and sex and use per-capita rates rather than proportions, which depend on each country’s age structure. Second, in disproportionality analyses, age and sex can confound or modify associations, and their distribution differs between databases and drugs; stratified or subgroup analyses are an option when databases are combined [27, 28]. Third, integrated databases share cases: FAERS receives copies of cases from other authorities [29], and restricting each database to its domestic reports reduces this overlap. Fourth, if the oldest patients are the least reported per user, signals specific to that age group may go unnoticed, which strengthens the case for active surveillance in this group.

### 4.5 Strengths and Limitations

This study compared six large databases with a common data model and definitions, against two different denominators, with exact age in four of them and with adjusted drug-by-drug comparisons. It used only domestic reports and had very few residual duplicates.

It also has limitations. The consumption sources differ: Denmark replaces the EEA, JADER uses DDD instead of persons, and Canada covers only older people and ATC level-4 classes, so the direction of the ratios is more comparable across databases than their magnitude. FAERS gives age for only half of its reports; if missingness depends on age, its ratios are biased. Age cut-offs do not fully coincide (EudraVigilance groups, JADER decades), and the user comparisons use different age contrasts. The population comparison does not account for health coverage or drug use by age, and it compares each group with the rest of the population, whose age structure also varies between countries; a common adult reference group would be cleaner, but EudraVigilance groups and JADER decades do not allow the same cut-off in all databases. In JADER, consumption data were from fiscal year 2023 and reports from 2019-2025. MEPS excludes nursing-home residents, and CIHI covers only public plans, which in 2021-2025 covered 88% of older people in those jurisdictions; if older users are missing from the denominator, their deficit of reports per user would be even greater. Reports include all routes and combinations, whereas users refer to specific ATC codes, and our lists of drugs also sold OTC are not official. Duplicates were not removed, although they were few, and the 2024-2025 populations are projections. Finally, this was an aggregate analysis: the ratios describe reporting, not the risk of reactions, so they cannot separate how often reactions occur from how often they are reported, and they were not adjusted for indication, comorbidity or seriousness.

## 5 Conclusions

In all six databases, older people, who have more diseases and use more medicines, have more reports per inhabitant than the rest of the population, but to very different degrees: the rate ratio for people aged ≥80 years ranges from 1.58 in VAERS to 4.21 in VigiMed. Relative to the users of the most used drugs, older people, although probably more susceptible to adverse reactions, have fewer reports per user in all four evaluable databases, and in Canada the gap widens at ≥85 years. Women have more reports per user than men in EudraVigilance, FAERS and Canada Vigilance, but not in JADER. Those who compare or combine these databases should stratify or standardise by age and sex, compare per-capita rates rather than proportions and, where possible, use drug-use denominators, which also reflect each system’s coverage.

## Data Availability

All data produced in the present study are available upon reasonable request to the authors

https://analyzer.pharosvigilance.com

## Declarations

### Availability of data and material

The aggregated counts are provided in Online Resource 1. The source databases are distributed by the European Medicines Agency, the FDA, Health Canada, Anvisa and the PMDA under their own terms of use, and the population and drug-use statistics are publicly available from the sources cited.

### Ethics approval

Not applicable. The study used only aggregated counts from pharmacovigilance databases and public population and drug-use statistics, with no personal data.

### Consent to participate

Not applicable.

### Consent for publication

Not applicable.

### Code availability

The analysis code is available from the corresponding author upon reasonable request.

### Author contributions

Francisco Rodríguez-Cabrera conceived the study and managed the project. Christine Wong ran the code and performed the analyses. Lucía Reguero reviewed and supplemented some of the tables. Daniel Harris and Jaime Garcia Cantero contributed ideas and critically revised the manuscript. All authors read and approved the final version.

## Electronic Supplementary Material

### Online Resource 1

(ESM_1.xlsx) Tables S1-S5. Tables S1-S4: one row per drug (per ATC level-4 class in Canada Vigilance) for EudraVigilance, FAERS, JADER and Canada Vigilance, with reports, percentage of women and of each age group among reports and users, crude ratios and Mantel-Haenszel rate ratios with 95% CIs. Table S5: percentage of each age group among reports and in the population, proportion ratio and rate ratio relative to the rest of the population, with 95% CIs, by database, scope (with and without vaccines), sex, age cut-off and year.

### Online Resource 2

(ESM_2.pdf) Figs. S1-S4: percentage of women and of older people among users (or DDD) versus reports for the 50 most used drugs, by database.

## Acknowledgements

We thank all the patients whose suspected adverse reactions are recorded in these databases, everyone who reported them (patients, consumers, healthcare professionals and marketing authorisation holders), and the staff of the agencies that collect, code and share these data.

## Author contributions

See Declarations.

